# Results of a three-arm pragmatic randomised controlled trial on continuous glucose monitoring in people with type 1 diabetes in South Africa

**DOI:** 10.64898/2026.12.03.26369588

**Authors:** Elena Marbán-Castro, Lorrein Muhwava, Sarah Girdwood, Tanja Kemp, Johanè Freitas, Yvonne Kamau, Michael Otieno, Dorcas Akach, Alba Morató, Sergi Sanz, Vincent Fiechter, Berra Erkosar, Mikaela Watson, Cathy Haldane, Beatrice Vetter, Sonjelle Shilton, Paul Rheeder, Maria Karsas, Michelle Carrihill, Joel A Dave

## Abstract

**Aims:** To compare continuous and periodic continuous glucose monitoring (CGM) with fingerprick self-monitoring of blood glucose (SMBG) in people with type 1 diabetes (T1D) in South Africa.

**Methods:** In this pragmatic three-arm randomised controlled trial at three public healthcare clinics, participants aged ≥4 years, with T1D and HbA1c levels ≥10% were randomised (1:1:1) to continuous CGM, periodic CGM (one sensor every 3 months) or SMBG (standard of care) for 9 months, with 6 months’ follow-up. All arms received diabetes education. The primary outcome was HbA1c, measured 3-monthly.

**Results:** A total of 248 individuals were recruited. Mean HbA1c levels decreased across all arms, with no statistically significant between-arm differences at month 9. Periodic CGM achieved significantly lower HbA1c than SMBG at month 3 (−0.80%; 95% CI: −1.56 to −0.04) and month 6 (−1.13%; 95% CI: −1.89 to −0.37). Periodic users spent more time in range than continuous users, whereas continuous users spent less time in the very low range. Diabetes-related hospitalisations, mostly DKA, were numerically fewer in both CGM arms. CGM scanning frequency was low.

**Conclusions:** Periodic CGM may be a pragmatic strategy in resource-constrained settings. Improvements across all arms suggest structured education and regular follow-up contributed to outcomes.

*Clinical Trials registration*: NCT05944718

## Introduction

There are approximately 19 million people living with type 1 diabetes (T1D) in low– and middle-income countries (LMICs) (1). T1D is underestimated due to missed diagnosis and scarcity of national incidence rates in some countries, such as South Africa, where the diabetes incidence rate is extrapolated from nearby countries (1). Self-monitoring of blood glucose (SMBG) is critical for glucose control in people with T1D and entails fingerprick glucose testing multiple times per day. Many people with T1D find it invasive and painful, often resulting in poor adherence. Furthermore, fingerprick SMBG only provides limited visibility on daily and nightly glucose profiles, meaning that hypo– and hyperglycaemic episodes can be missed or detected with delay.

The use of minimally invasive continuous glucose monitoring (CGM) in diabetes management circumvents these challenges. CGMs have several benefits in the management of diabetes, allowing for more frequent and precise glucose monitoring, which can help identify glycaemic patterns and trends, leading to better decision-making regarding insulin dosing, dietary adjustments, and physical activity (2). This can lead to reducing risks of hypoglycemia, hyperglycaemia and glycaemic variability compared to traditional SMBG (2). Interstitial glucose measurement by CGM is used to guide therapy changes due to its complementary metrics, such as time in range (TIR) (70–180Nmg/dL, [3.9–10.0 mmol/L]), time below range (TBR) (<70Nmg/dL, [<3.9 mmol/L]) and time above range (TAR) (>180Nmg/dL, [>10.0 mmol/L]) (3). A systematic review of real time CGM and intermittently scanned CGM use effects on glycaemic control in diabetes showed that CGM was associated with a modest reduction in HbA1c (weighted mean difference (WMD) –0.17%, 95% CI –0.29 to –0.06, I 2 = 96.2%), increase in time in range (TIR) (WMD 70.74 min, 95% CI 46.73-94.76, I 2 = 66.3%), and lower time above range (TAR) and time below range (TBR) (4). In the subgroup analysis (restricted to glucose monitoring modality, diabetes type background therapy and reason for using CGM) real time CGM led to higher improvement in mean HbA1c (WMD –0.23%, 95% CI –0.36 to –0.10, p < 0.001), TIR (WMD 83.49 min, 95% CI 52.68-114.30, p < 0.001), and TAR (5). Several studies have demonstrated the benefits of CGM in improving glycaemic control in patients with T1D (6–8) and type 2 diabetes (T2D) (9–12). Studies have also shown the benefits of CGM in reducing the frequency of hypoglycaemic events (13) and diabetes-related hospitalisations (14). It has been suggested that CGM appears to be cost-effective for people living with T1D, by reducing short– and long-term complications, especially for those patients with suboptimal management or at risk of severe hypoglycaemia (15).

Despite the well-documented clinical benefits of CGM (5,16–18), there is a substantial evidence gap on the use of CGM in people with T1D in LMICs, particularly in African countries where HbA1c levels remain unacceptably high (19). There is also a lack of evidence evaluating different use cases (20–23). There are no randomised trials conducted in South Africa that evaluate the impact of CGM compared with standard of care glucose monitoring on HbA1c levels and other clinical outcomes in people with T1D. Furthermore, it has not been investigated if periodic, as opposed to continuous use of CGM provides clinical benefit.

The objective of this trial was to assess the impact of CGM (Intervention) on glucose levels (Outcome) compared with standard of care (Comparator) in people with T1D in South Africa (Population) (24). This trial aims to evaluate the effectiveness, feasibility, acceptability and cost of periodic and continuous use of CGM among people with T1D in South Africa.

## Methods

### Objectives

The primary objective was to assess the impact of continuous and periodic CGM use on glucose levels in comparison to standard of care in people with T1D. The secondary objectives were to assess the impact of continuous and periodic CGM use on glycaemic variability and hospital-related diabetes complications.

### Patient and public involvement

A lived experience group of people living with diabetes (SA Diabetes Advocacy) advised on study design for protocol development, stakeholder workshops and language matters narrative for findings.

### Trial design

This was a pragmatic three-arm, randomised controlled trial of CGM (continuous and periodic use) compared to standard of care [1:1:1] in people with T1D, 4 years of age and older, attending public healthcare centers in South Africa.

### Trial setting

The trial was conducted in three diabetes clinics in the public healthcare sector across 2 Provinces (Gauteng and Western Cape) in South Africa: the diabetes clinic at Groote Schuur Hospital in Cape Town; the paediatric diabetes clinic at Red Cross War Memorial Children’s Hospital in Cape Town; and the adult and paediatric diabetes clinic at Steve Biko Academic Hospital in Pretoria.

### Eligibility criteria

The trial included a 9-month intervention period during which participants wore CGMs and a 6-month follow-up. Enrolment took place from the 11th of September 2023 to the 6th of June 2024. People with T1D attending the study clinics were pre-screened. Those fulfilling eligibility criteria were invited to participate in the study. Eligible participants were minors (over 4 years of age) and adults with T1D whose HbA1c levels (within the past 3 months) were ≥10% (86 mmol/mol) and no record of an HbA1c <N8%N(<64 mmol/mol) within the past 9 months.

### Intervention and comparator

Participants were randomly assigned (1:1:1) to three study arms differing in glucose monitoring strategy. Arm 1 involved continuous use of a CGM device worn on the upper arm throughout the intervention period. Arm 2 involved periodic CGM exposure, with participants wearing the sensor for a 2-week period every 3 months during the 9-month intervention; one week prior to and one week following each scheduled visit. Arm 3 received standard of care consisting of SMBG using conventional capillary glucometers according to routine clinical practice.

### Outcomes

The primary outcome was the mean percent HbA1c levels (reported as the National Glycohemoglobin Standardization Program, NGSP, %) throughout the follow-up for the 3 study arms. Key secondary outcomes were glycaemic variability and the number of hospitalisations in each arm. Glycaemic variability was assessed using the estimates of coefficient of variation (CV) for glucose concentrations (with 95% confidence intervals), TIR, TBR, and TAR for participants in Arms 1 and 2. TIR was defined as 3.9 – 10.0 mmol/L. TBR was divided into “Low” (3.0 – 3.8 mmol/L) and “Very low” (<3.0 mmol/L) and TAR was divided into “High” (10.1 – 13.9 mmol/L) and “Very High” (>13.9 mmol/L). These variables were computed from the CGM data of each participant, where each measurement was classified into one of the five categories. The number of hospitalisations (including those related to diabetes complications) per participant was retrieved from the Severe Adverse Events (SAE) form.

### Safety assessment and harms

Harms were prespecified and assessed using a structured safety framework aligned with medical-device clinical investigation standards. Investigators at sites notified the sponsor (FIND) within 24 hours of awareness and to the institutional boards according to local requirements. All SAEs were followed until resolution or clinical stabilisation, and causality was assessed by Medical Review Board meetings.

### Sample size calculation

The trial was powered to detect a 2% change in HbA1c following continuous use of a CGM device (determined by expert consultation) and assuming an effect size of 0.2. A total sample size of 246 participants (82 in each arm) was estimated to provide 80% power to detect within– and between-group differences at the 5% significance level (using repeated measures analysis of variance [ANOVA]) (24).

### Allocation concealment

Before enrolment, a FIND statistician generated a block randomisation list (blocks of 6 and 9). Research assistants had no access to this sequence. They entered the participant’s ID into OpenClinica, which returned the assigned arm. Because site 01 did not achieve the planned recruitment target, unused randomisation numbers from the original allocation schedule were reassigned to site 02, so the sequence and concealment were preserved.

### Blinding

Blinding was not done because the intervention involved wearing a visible CGM on the arm, making treatment allocation apparent to participants and healthcare providers.

### Device

The intervention used an intermittently scanned CGM device, Freestyle Libre 1 (FSL1) by Abbot, which is considered low risk to trial participants as it is approved by the FDA, registered for use by SAHPRA and has the CE mark. The CGM sensors were used with the readers provided. All devices used in the study were purchased directly from the local manufacturer (Abbott South Africa).

### Laboratory methods

At Steve Biko and Groote Schuur hospitals, HbA1c was measured by the National Health Laboratory Service (NHLS) using high-performance liquid chromatography (HPLC) Bio-Rad Variant II (25, 26, 27). At Red Cross Children’s Hospital, the standard of care for HbA1c measurement is the point of care (POC) DCA Vantage Analyzer by Siemens (28). Its reportable range is from 2.5% to 14%, so samples over 14 were tested by NHLS.

### Data collection

Data was collected in paper-based case report forms (CRFs) and entered into a validated electronic data capture system, OpenClinica. HbA1c levels were measured according to standard of care every 3 months. Diabetes education was conducted at all study visits.

### Analysis populations

The Intention-to-Treat (ITT) population included all participants enrolled who completed the baseline visit, regardless of protocol adherence or availability of follow-up measurements. The ITT population was used to describe overall study participation and retention, sociodemographic factors, primary and secondary outcomes. The fully Complied (FC) population includes participants who fully adhered to the study protocol by attending all scheduled visits and, additionally for those in arms 1 and 2, achieving a minimum of 70% CGM active time (calculated per participant per day) across the entire study period, based on the literature (29,30). Active time was defined from available CGM readings, and therefore it is a composite of wear time and scan frequency during the allocated period of CGM insertion per participant. In order not to lose any CGM data, participants were instructed to scan the sensor at least every 8 hours. All primary and secondary analyses were conducted using ITT and the FC populations. Sensitivity analyses were performed using the FC population to explore robustness to adherence levels. Results focus on the ITT population, with FC population results presented in the Supplementary Material.

### Statistical methods

The primary outcome, HbA1c levels across the three study arms, was analyzed using a linear mixed-effects model (LMM) including Treatment Arm, Visit, and their interaction as fixed effects. To adjust for potential confounding and baseline characteristics, the model also included age, gender, and the laboratory method used as fixed covariates. To account for the repeated measurements and the longitudinal nature of the data, a random intercept for each participant was included. Statistical significance for the fixed effects was determined via analysis of variance (ANOVA). Post-hoc pairwise comparisons were performed using estimated marginal means, with Benjamini-Hochberg’s adjustment applied within each visit to account for multiple testing across study arms.

Regarding the secondary outcomes, glycaemic variability and TIR, TBR, and TAR were assessed through CGM data. Metrics were summarized per participant and wear period. Specifically, the CV for each participant was calculated by dividing the standard deviation by the mean glucose value using all available CGM data captured up to 3, 6, and 9 months. Individual CV values were aggregated by the study arm, reported through the mean and corresponding 95% confidence intervals (CI), using the standard normal approximation. To evaluate the effect between the two arms, independent t-tests were utilized. These comparisons are presented as the mean difference (arm 2 minus arm 1) with its associated 95% CI to indicate the precision and direction of the observed effect for each period. TIR measures were reported as percentages and calculated every two weeks for arm 1 to evaluate their trend across the whole intervention period. To compare arms 1 and 2, these measures were also calculated during the weeks that Arm 2 participants wore the device (the weeks immediately preceding and following each study visit).

Healthcare utilization was evaluated by examining the number of hospitalizations per group. This analysis included summaries of all-cause hospitalizations and diabetes-related hospitalizations. For these outcomes, only descriptive counts and percentages, or the mean number of events per participant, accompanied by standard deviations (SD) were reported. Diabetes-related hospitalizations were further categorized into clinical subtypes, specifically DKA, hypoglycaemia, and hyperglycaemia, with descriptive summaries provided for each category.

CGM scanning behavior was described both for self-reported and CGM data, through median and first and third quartiles.

All analyses were performed using R software (version 4.5.0). Linear mixed-effects modelling was conducted using the *lme4* and *stats* libraries, with post-hoc contrasts performed via the *emmeans* library. Data processing and table generation utilized the *tidyverse* and *gtsummary* frameworks, while all graphical visualizations were generated using the *ggplot2* package.

### Open Science

This trial was registered in the Registry of Clinical Trials under the code <u>NCT05944718</u> on July 13, 2023. The trial protocol was already published. The Statistical Analysis Plan and study databases will be made openly available upon publication via [placeholder for Zenodo link]. Results were reported based on the CONSORT 2025 statement (31,32).

### Changes to trial protocol

In November 2024, the manufacturer discontinued the Freestyle Libre 1 (FSL1), and participants were transitioned to the FreeStyle Libre 2 (FSL2) sensors and readers. Although FSL2 has real-time capabilities, it was used in an intermittent scanning mode for consistency with FSL1. Other changes are described in the Supplementary Appendix: a switch to a private laboratory after the June 2024 NHLS cyber-attack, and analysis populations removed from the statistical analysis plan.

### Ethics

The protocol was approved by the Faculty of Health Sciences Research Ethics Committee at the University of Pretoria (330/2023) and the Human Research Ethics Committee at the University of Cape Town (HREC REF 558/2023). Written, informed consent to participate in the trial was obtained from all participants and/or their parents/caregivers.

## Results

### Participants flow and recruitment

A total of 2106 individuals were pre-screened, of whom 409 were screened for eligibility and 251 were confirmed eligible to participate and were recruited (Figure S2). A total of 248 participants were enrolled, randomised and completed the baseline visit, forming the ITT population. A total of 21 participants withdrew during the study or were lost to follow up, leading to a study population at the end of the study of 75 participants in Arm 1, 79 in Arm 2 and 73 in Arm 3, representing a retention rate of 92% (Figure S2). For each group, losses and exclusions together with reasons are shown in Figure S2. The ITT population included 83, 85 and 80 participants. A subset of participants achieved the visit and active-time threshold (>=70%) required for classification as FC, resulting in smaller FC sample sizes across arms: 26 (Arm 1), 41 (Arm 2), and 71 (Arm 3) (Figure S2).

### Sociodemographic data

From the 248 participants enrolled, most were women/girls across arms (61.4% in arm 1, 64.7% in arm 2 and 55.0% in arm 3) (Table S1). The median age ranged from 15.8 in Arm 1, to 16.1 in Arm 2 and 18 years in Arm 3. Over half of the trial participants were adolescents aged 10 to 19 years (51.8%, 47.1%, and 51.3% respectively for arms 1 to 3), followed by adults (38.6%, 40.0%, and 42.5%) and a smaller proportion of children aged 4 to 9 years (9.6%, 12.9% and 6.3%). Education was similarly distributed across categories and arms. Median years living with T1D were 7 in Arm 1, 7 in Arm 2 and 10 years in Arm 3 (Table S1). Sociodemographic data of the FC participants is included in the Supplementary materials (Table S2). Baseline characteristics were balanced across arms.

### HbA1c variations across arms and time

The mean HbA1c levels for the ITT population decreased from baseline values of 12.3%, 11.9% and 12.3% in Arms 1, 2 and 3, to 11.3%, 11.1%, and 11.4%, respectively, at month 9, the intervention period endpoint (Table S3, Supplementary file). Six months after the intervention (month 15), the mean HbA1c levels increased to 11.8%, 11.5%, and 11.8%, but were still below baseline levels (Table S3). Adjusted mean HbA1C differences were statistically significant between Arms 2 and 3 at month 3 (–0.80) and at month 6 (–1.13), (Figure 1A and Table 2). No statistically significant differences between arms were observed at month 9 for the ITT population (Arm 2 vs. 3: –0.36 [-1.09, 0.37]). HbA1c was reduced by 1 percentage point by month 6 for the periodic (Arm 2) and for all arms at month 9 (Figure 1B). Adjusted mean HbA1c differences were statistically significant between Arms 1 and 3 and Arms 2 and 3 at month 6 in the FC population (Figure S3 and Table S4, supplementary file).

**Figure 1.**
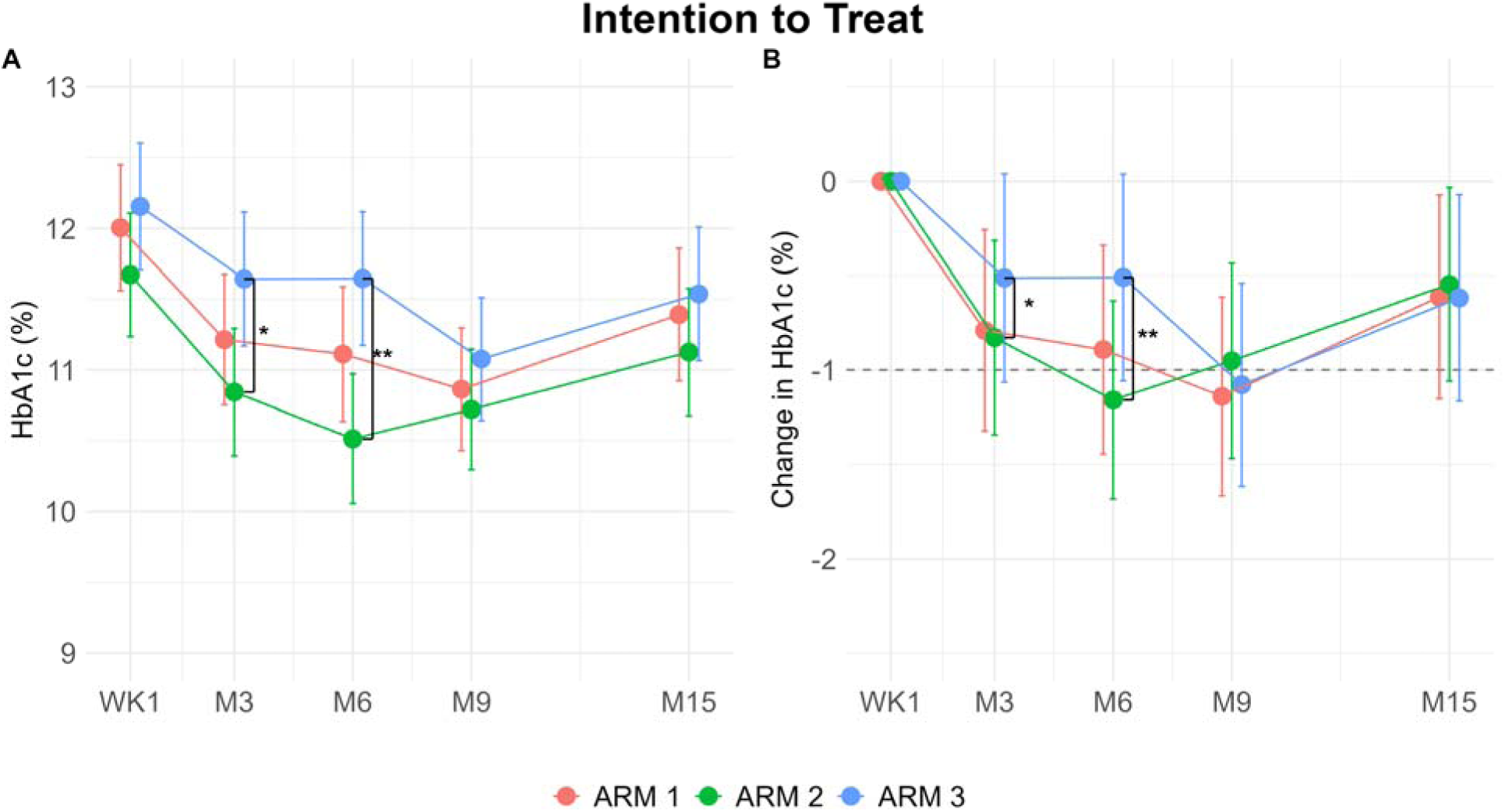
Adjusted HbA1c levels and change from baseline over time by trial arm for the ITT population Arm 1: Continuous CGM use, Arm 2: Periodic CGM use, Arm 3: Standard of care, WK: week; M: month. Panel A show the estimated marginal mean HbA1c levels (%) over time. Panel B represents the estimated mean change from baseline (Week 1) in HbA1c levels. All values are derived from a linear mixed-effects model. Solid points and connecting lines represent the estimated means, while vertical error bars denote the 95% confidence intervals. The vertical segments with corresponding asterisks indicate statistically significant differences between the compared trial arms at specific visits (*** p < 0.001, ** p < 0.01, * p < 0.05). P-values were calculated from pairwise contrasts of estimated marginal means and adjusted for multiple comparisons using the Benjamini-Hochberg’s method. The dashed line in B marks clinical significance in change.

**Table 2.**
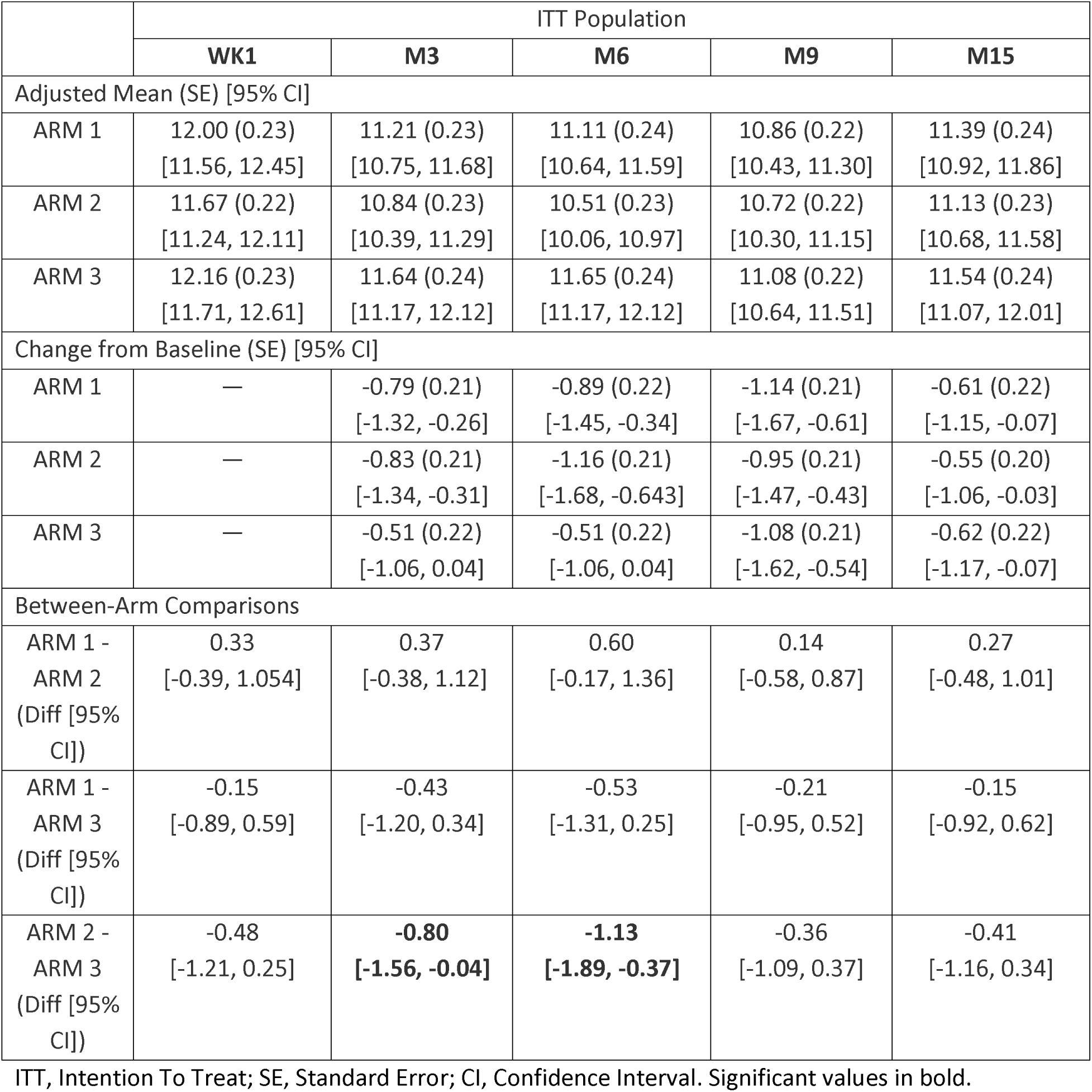
Linear mixed-effects model fitted values by arm and change between arms for HbA1c levels (%) by visit for the ITT.

|  | ITT Population |  |  |  |  |
|  | **WK1** | **M3** | **M6** | **M9** | **M15** |
|---|---|---|---|---|---|
| Adjusted Mean (SE) [95% CI] |  |  |  |  |  |
| ARM 1 | 12.00 (0.23)<br>[11.56, 12.45] | 11.21 (0.23)<br>[10.75, 11.68] | 11.11 (0.24)<br>[10.64, 11.59] | 10.86 (0.22)<br>[10.43, 11.30] | 11.39 (0.24)<br>[10.92, 11.86] |
| ARM 2 | 11.67 (0.22)<br>[11.24, 12.11] | 10.84 (0.23)<br>[10.39, 11.29] | 10.51 (0.23)<br>[10.06, 10.97] | 10.72 (0.22)<br>[10.30, 11.15] | 11.13 (0.23)<br>[10.68, 11.58] |
| ARM 3 | 12.16 (0.23)<br>[11.71, 12.61] | 11.64 (0.24)<br>[11.17, 12.12] | 11.65 (0.24)<br>[11.17, 12.12] | 11.08 (0.22)<br>[10.64, 11.51] | 11.54 (0.24)<br>[11.07, 12.01] |
| Change from Baseline (SE) [95% CI] |  |  |  |  |  |
| ARM 1 | — | -0.79 (0.21)<br>[-1.32, -0.26] | -0.89 (0.22)<br>[-1.45, -0.34] | -1.14 (0.21)<br>[-1.67, -0.61] | -0.61 (0.22)<br>[-1.15, -0.07] |
| ARM 2 | — | -0.83 (0.21)<br>[-1.34, -0.31] | -1.16 (0.21)<br>[-1.68, -0.643] | -0.95 (0.21)<br>[-1.47, -0.43] | -0.55 (0.20)<br>[-1.06, -0.03] |
| ARM 3 | — | -0.51 (0.22)<br>[-1.06, 0.04] | -0.51 (0.22)<br>[-1.06, 0.04] | -1.08 (0.21)<br>[-1.62, -0.54] | -0.62 (0.22)<br>[-1.17, -0.07] |
| Between-Arm Comparisons |  |  |  |  |  |
| ARM 1 - ARM 2 (Diff [95% CI]) | 0.33<br>[-0.39, 1.054] | 0.37<br>[-0.38, 1.12] | 0.60<br>[-0.17, 1.36] | 0.14<br>[-0.58, 0.87] | 0.27<br>[-0.48, 1.01] |
| ARM 1 - ARM 3 (Diff [95% CI]) | -0.15<br>[-0.89, 0.59] | -0.43<br>[-1.20, 0.34] | -0.53<br>[-1.31, 0.25] | -0.21<br>[-0.95, 0.52] | -0.15<br>[-0.92, 0.62] |
| ARM 2 - ARM 3 (Diff [95% CI]) | -0.48<br>[-1.21, 0.25] | **-0.80<br>[-1.56, -0.04]** | **-1.13<br>[-1.89, -0.37]** | -0.36<br>[-1.09, 0.37] | -0.41<br>[-1.16, 0.34] |

ITT, Intention To Treat; SE, Standard Error; CI, Confidence Interval. Significant values in bold.

### Glycaemic variability

Although there was no significant difference in glucose variability between the two CGM strategies, the continuous CGM arm (Arm 1) showed consistently lower glucose variability values compared to the periodic CGM arm (Arm 2) across all timepoints and for both analysis populations (Table S6, Supplementary file). In the FC population, significant differences by arm were found at month 3 (–4.5 [– 8.8, –0.1]) (Supplementary file Table S6).

### Time in range (glucose distribution profiles)

In the ITT population, TIR declined for Arm 1 participants from 28.1% at the start of the trial to 22.5% at the end of the trial (Figure 2). Across the study period, the time spent in “very low” range declined from 3.4% at the start of the trial to 1.4% at the end point and TBR (categories Low and Very Low) moved from 8% to 5.5% (Figure 2). Time in “very low” range in the FC population went from 1.4% to 1% (Figure S4, supplementary file).

**Figure 2.**
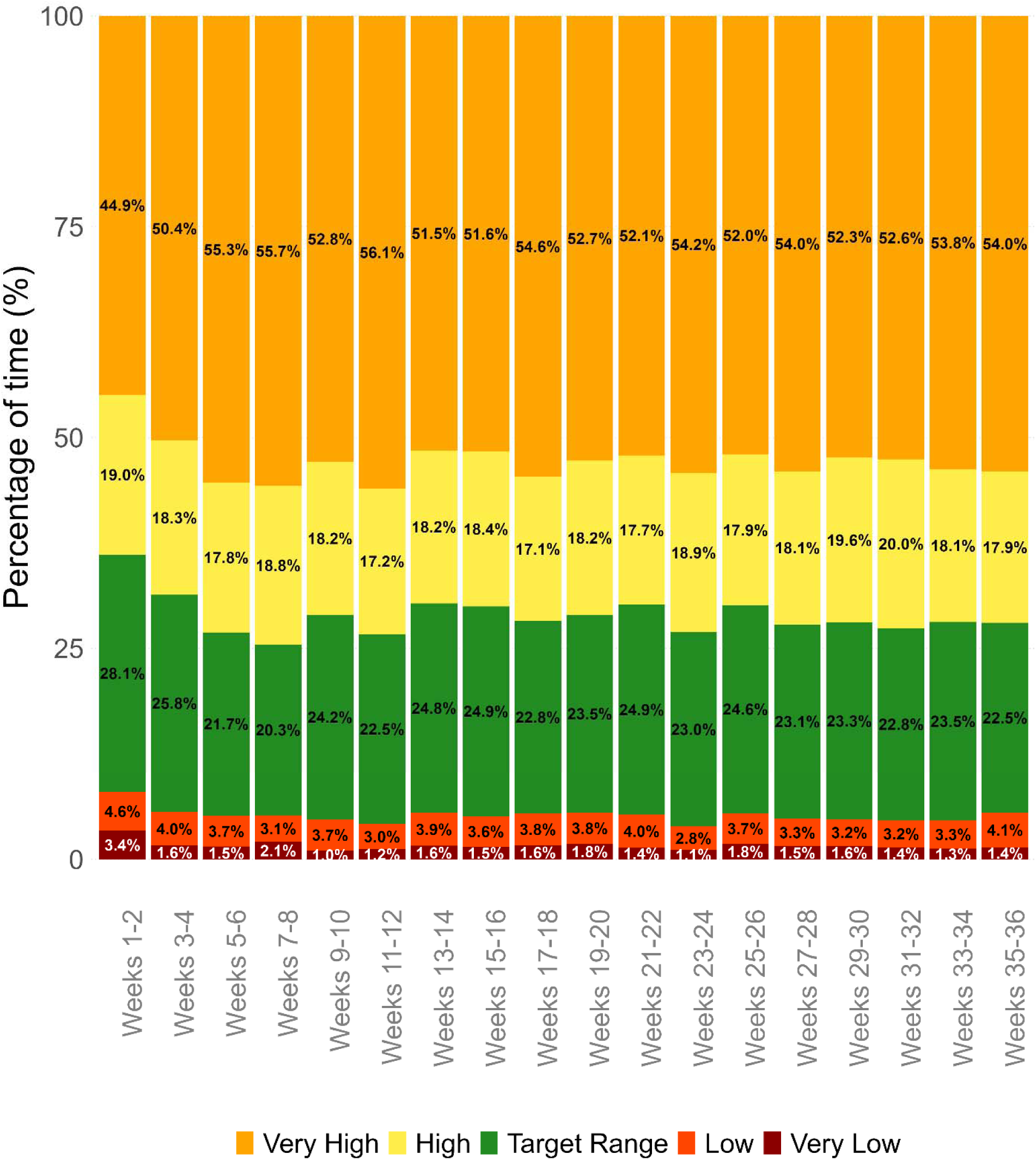
Time in range for the continuous CGM arm (Arm 1) in the ITT population. Across the trial period, Arm 2 participants spent a greater proportion of time in target range than Arm 1 participants in the ITT population; ranging from 28.7% to 36.3% across study timepoints, compared with 30.2 % to 20.4% in Arm 1 (Figure 3). A similar pattern was observed in the FC population (Figure S5, supplementary file).

**Figure 3.**
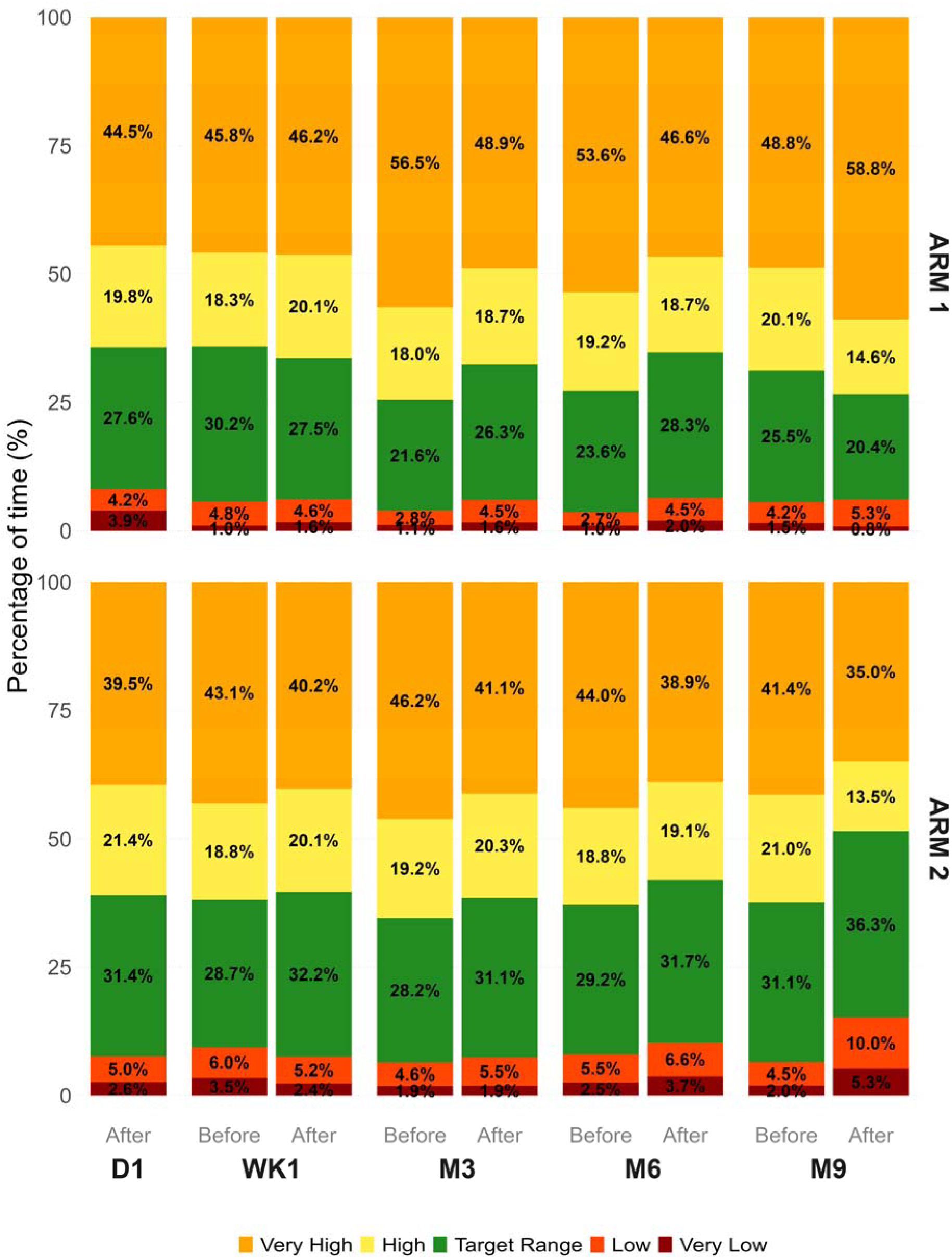
Time in ranges for the continuous CGM arm (Arm 1) and the periodic CGM arm (Arm 2), by exposure to study visit, in the ITT population.

M: month

### Hospitalisations

Hospitalisations during the 9-month intervention period were analysed for the ITT population who remained in the trial at month 9 (Arm 1: n=76; Arm 2: n=78; Arm 3: n=72) (Table 3). At least one hospitalisation was reported for 17 participants (22.4%) in Arm 1, 17 (21.8%) in Arm 2, and 16 (22.2%) in Arm 3. The mean number of hospitalisations per participant was 0.30 (SD 0.63), 0.28 (SD 0.60), and 0.43 (SD 1.02) in Arms 1, 2, and 3, respectively, with total hospitalisations of 23, 22, and 31 across arms. Most hospitalisations were diabetes-related, occurring at least once for 13 participants (17.1%) in Arm 1, 15 (19.2%) in Arm 2, and 15 (20.8%) in Arm 3, with a higher total number of diabetes-related hospitalisations in Arm 3 (n=30) compared to Arms 1 (n=17) and 2 (n=20). DKA was the most frequent cause of diabetes-related hospitalisation across all arms, accounting for 13, 15, and 21 events in Arms 1, 2, and 3, respectively. Findings in the FC population were broadly consistent with the ITT population (Table S7, supplementary file).

**Table 3.** Hospitalisations per arm for the ITT population during the 9-month intervention period.

|  | ARM 1<br>**N = 76** | **ARM 2**<br>**N = 78** | **ARM 3**<br>**N = 72** |
|---|---|---|---|
| Participants with ≥1 hospitalisation | 17 (22.4%) | 17 (21.8%) | 16 (22.2%) |
| **Mean (SD) number of hospitalisations per participant** | 0.30 (0.63) | 0.28 (0.60) | 0.43 (1.02) |
| **Total number of hospitalisations** | 23 | 22 | 31 |
| Participants with ≥1 diabetes-related hospitalisation | 13 (17.1%) | 15 (19.2%) | 15 (20.8%) |
| **Mean (SD) number of diabetes-related hospitalisations per participant** | 0.22 (0.53) | 0.26 (0.59) | 0.42 (1.02) |
| **Total number of diabetes-related hospitalisations** | 17 | 20 | 30 |
| Participants with ≥1 DKA hospitalisation | 9 (11.8%) | 11 (14.1%) | 14 (19.4%) |
| **Total number of DKA hospitalisation events** | 13 | 15 | 21 |
| Participants with ≥1 hypoglycaemic hospitalisation | 2 (2.6%) | 4 (5.1%) | 3 (4.2%) |
| **Total number of hypoglycaemic hospitalisation events** | 2 | 4 | 5 |
| Participants with ≥1 hyperglycaemic hospitalization | 2 (2.6%) | 1 (1.3%) | 3 (4.2%) |
| **Total number of hyperglycaemic hospitalisation events** | 2 | 1 | 4 |

### CGM scanning behaviour

CGM scanning frequency was low and comparable across both arms throughout the trial (Table S8, supplementary file). Self-reported scans per day remained stable around 4 scans/day in both arms from week 1 through month 9. Estimated scans, based on CGM data downloads, during a week prior to the study visit, followed a similar pattern, ranging from 2 to 5 scans/day across timepoints. Scans per active day, a day when participants scanned the CGMs at least once, were higher (4 to 6 scans/day), but with a slight decline observed between week 1 and month 9.

## Discussion

The ACCEDE trial is the largest randomised controlled trial conducted to date among people living with T1D in the public healthcare sector, and the first pragmatic clinical trial to assess clinical outcomes of different CGM use strategies compared to standard of care in Southern Africa. At month 9, no statistically significant differences in HbA1c were observed between arms. However, the periodic CGM arm showed statistically significant reductions in HbA1c at 3 and 6 months compared with the standard of care. Beyond HbA1c, participants in the periodic CGM arm spent slightly more TIR compared to those using CGM continuously. Participants in the continuous CGM arm spent less time in the very low glucose range, reducing their probabilities of experiencing hypoglycaemic events. Although the trial was not powered to detect statistically significant differences in hospitalisation outcomes, a trend towards higher diabetes-related hospitalisation rates, predominantly driven by DKA events, was observed in the standard of care arm compared with both intervention arms. Similarly, others showed that CGM used over a 6-month period in young children with T1D did not improve TIR but did significantly reduce hypoglycemia (35). The use of isCGM in people with T1D improves HbA1c, TIR, and hypoglycemia (36). Our findings underscore that CGMs, used periodically, in resource-limited settings, may still yield meaningful glycaemic benefits.

The attenuated HbA1c findings were not unexpected given the characteristics of the enrolled population. Participants with HbA1c ≥10% at baseline face substantial barriers to glycaemic improvement. Adolescents, who constituted the majority of the trial’s population, present challenges to sustained diabetes self-management. In line with our results, others found that a nurse-led intervention to improve HbA1c did not show a significant benefit in adolescents with T1D (37). The complexities of behavioural change, especially during adolescence, and the multiple systemic, individual, and healthcare factors that influence diabetes management might play a key role (37). There are different factors that might influence CGM behaviours and long-term outcomes for diabetes management, especially for the youth and their caregivers (38).

HbA1c reductions of >0.4% are generally considered a clinically meaningful change (39). In our study, HbA1c levels decreased by approximately one percentage point across all three arms over the course of the trial. Even modest reductions in HbA1c are associated with reductions in microvascular risk (40–43). Meta-analyses generally report modest but statistically significant HbA1c reductions with CGM compared with SMBG, typically in the range of −0.17% to −0.23% (5,6). While earlier evidence suggested smaller HbA1c benefits with isCGM compared with rtCGM; updated evidence, including the FLASH-UK trial, demonstrated clinically meaningful HbA1c improvements of approximately −0.5% with isCGM in routine care settings, alongside improvements in TIR and reduced hypoglycaemia (7). In contrast, ACCEDE observed numerically larger HbA1c reductions (ranging from −0.2% to −1.13%) in a younger and more clinically complex real-world cohort. However, the substantial glycaemic variability and behavioural heterogeneity within this population resulted in greater uncertainty around the effect estimates, such that only the largest HbA1c reductions (>1%) reached statistical significance. By the end of the study, HbA1c levels increased relative to the post-intervention period yet remained below baseline values across all arms, suggesting a degree of durable glycaemic benefit beyond the active intervention period. Since there was an equal clinically meaningful reduction in HbA1c in all 3 arms, the reduction in HbA1c cannot be attributed to the use of CGM use alone. Structured diabetes education was delivered to all participants regardless of arm allocation, and the site in Pretoria gained access to a diabetes specialist nurse for the first time, during the trial.

CGM adherence differed between intervention arms. Only 32% of participants in the continuous arm were fully compliant, compared to 48% of those in the periodic arm. The low adherence to CGM is not a surprising result given that this trial specifically recruited individuals with high HbA1C levels (HbA1c ≥10%), who experienced difficulties with diabetes self-management. In addition, the isCGM technology evaluated in this trial required active user engagement and frequent scanning to fully realise potential benefit. Potential technological fatigue after the first 6 months of continuous CGM use cannot be excluded as a contributing factor to the attenuation of effects over time. Additionally, average CGM scans per day were far below international benchmarks for optimal CGM engagement, which recommend more than 10 scans per day (7). CGM alone did not translate into the higher engagement typically expected with this technology (45). Scanning frequency in both arms remained comparable to what has been reported for SMBG, rather than reflecting the enhanced engagement reported in high-income settings where CGM use is established. Participants were advised to scan as frequently as they would SMBG, or even more, at least 3 times per day. Intensive messaging promoting frequent scanning and great engagement with CGM data is key to reaching high scanning frequency and potentially clinical outcomes.

Several limitations should be considered. The inclusion of only participants with HbA1c ≥10% limits generalisability to broader T1D populations. Secondly, the trial evaluated isCGM rather than rtCGM, which represents the predominant form of CGM currently available on the market. Unlike rtCGM systems, isCGM requires users to actively scan the sensor to access glucose readings and does not provide automatic real-time alerts for hypo– or hyperglycaemia. The findings may therefore not be generalisable to rtCGM technologies, which may achieve higher engagement and different clinical outcomes through automated alerts and reduced reliance on user-initiated scanning. Third, a cyberattack on the national laboratory system affected sample results around months 6 to 9; statistical models accounted for differences in laboratory method as a mitigation measure. An unanticipated supply chain disruption, because of the sensor upgrading, necessitated transition from FSL1 to FSL2 during the trial, requiring retraining of participants. The choice of a 9-month primary endpoint was somewhat arbitrary and represents a limitation, particularly as evidence from flash glucose monitoring studies suggests HbA1c improvements may wane or plateau by this timepoint (46). We therefore also evaluated outcomes at 3 and 6 months, where larger treatment effects were observed.

Future research should focus on child and adolescent population groups to better understand the drivers of CGM use in this population, as well as the effectiveness of different CGM use strategies, with different times of periodic use, over a longer time period, as the impacts of education might take time to be reflected in sustained self-management changes and improved glycaemic outcomes. Future trials should also consider incorporating blinded CGM periods in the standard-of-care arm to enable direct comparisons of TIR and other glycaemic variability metrics across intervention groups before and after CGM exposure.

## Conclusion

Trial participants demonstrated clinical improvements in glucose levels over time, with early statistically significant differences observed between the periodic CGM and the control arm at months 3 and 6. However, there were no statistically significant differences at month 9. Although not statistically significant, a trend toward higher hospitalisation rates was observed in the control arm compared with the CGM arms. Improvements across all arms suggest that continuous, structured diabetes education and regular clinical follow-up contributed to outcomes and could sustain diabetes management goals.

## Abbreviations

CGM, continuous glucose monitoring; CI, confidence interval; DDS: Diabetes Distress Score; FGD: Focus Group Discussion, GMSS Glucose Monitoring Satisfaction Survey, HRQoL Health Related Quality of Life; HbA1c, glycated haemoglobin; IRB, Institutional Review Board; HCP: Health care provider; LMIC, low– and middle-income countries; NGSP, National Glycohemoglobin Standardization Program; NHLS, National Health Laboratory Service; PRECIS, PRagmatic Explanatory Continuum Indicator Summary; SAE, serious adverse event; T1D, type 1 diabetes; TAR: time above range; TIR: Time in range; TBR: Time below range.

## Declarations

### Ethics approval and consent to participate

The protocol was approved by the Faculty of Health Sciences Research Ethics Committee at the University of Pretoria (330/2023) and the Human Research Ethics Committee at the University of Cape Town (HREC REF 558/2023). Written, informed consent to participate in the trial was obtained from all participants and/or their parents/caregivers.

## Consent for publication

No participant details, images, or videos are included in this study. This section is therefore not applicable.

## Availability of data and materials

De-identified individual participant-level data will be available at the following link (placeholder for zenodo). Study protocol was already published (24).

## Authors’ contributions

Conceptualization: EM-C, LM, BE, BV, CH, SSh, PR, JAD, MC, MK.

Data curation: MO, DA, BE, MW, AM, SS.

Formal analysis: AM, SS.

Funding acquisition: BV, SSh, CH.

Investigation: EM-C, LM, SG, TK, JF, PR, JAD, MC, MK.

Methodology: EM-C, LM, BE, MK, SG, TK, JF, PR, JAD, MC, MK.

Project administration: EM-C, LM, YK, VF, BV, CH, SSh.

Software: MO, DA, AM, SS.

Supervision: EM-C, LM, BV, CH, SSh, PR, JAD, MC, MK.

Visualization: AM, SS.

Writing – original draft: EM-C.

Writing – review & editing: EM-C, LM, SG, TK, JF, YK, MO, DA, AM, SS, VF, BE, MW, BV, CH, SSh, PR, JAD, MC, MK.

## Data Availability

All data produced in the present study are available upon reasonable request to the authors

## Acknowledgements

We thank all study participants and their families. We would also like to acknowledge all staff that were key to study completion: Razana Allie, Cleon Lekabe, Mary Jane Van Zyl, Mpho Simila, Prof Ian Ross, Dr William Toet, Dr Sophie Davies-Van Es, Dr Melanie Moyo, Dr Maleeka Abrahams-Kahaar, Dr Hanadi Alganeeb, Buyelwa Majikela-Dlangamandla, Neil Meiring, Tyamkazi Nqekeza, Lisa van Wyk, Dr Wayne S. Rajah, Dr Amith Ramcharan, Dr Lindsay Rajah, Dr Deepika Goolab, Laura Symmonds, Lindi Gqamana, Santie Horn, Sergi Sanz, Joseph Ndungu, Ntombi Sigwebela, Dayo Adetifa, Emilie Alirol, and Olga Denisiuk.

