## Supplementary Appendix for "Results of a three-arm pragmatic randomised controlled trial on continuous glucose monitoring in people with type 1 diabetes in South Africa"

**Supplementary file**

**Additional changes to trial protocol**

In June 2024, the National Health Laboratory Service (NHLS) became the victim of a cyber-attack affecting the South African public health laboratory system (1). The entire NHLS system became unavailable, with no access to documents, laboratory systems, or electronic sample testing (1). As a mitigation plan, a private laboratory (Ampath) was hired to continue. A Bland-Altman analysis was conducted to compare NHLS and DCA Vantage methods to the private laboratory with the results from those participants who had results analysed by both methods (Figure S1). To account for this measurement of heterogeneity, the laboratory source was included as a fixed effect in the primary modeling. This adjustment controls the systematic differences between methods and prevents laboratory-specific bias from confounding the primary outcomes (see Supplementary file for more detail).

The statistical analysis plan (SAP) analysis included the intention to treat (ITT), modified intention to treat (MITT), partly compliant (PC), and fully compliant (FC) populations. The MITT and PC populations were excluded from the final analysis due to their similarity to the ITT and FC populations.

**Laboratory methods** and **Figure S1**

In the South African public healthcare system, the quantification of HbA1c is performed by High-Performance Liquid Chromatography (HPLC), acknowledged for its accuracy and specificity (2). The National Health Laboratory Service (NHLS) implements this methodology across various centers, ensuring standardized measurements (3). In Steve Biko Hospital, and Groote Schuur Hospital Diabetes clinic the HbA1c levels are performed, as per standard of care, by the NHLS laboratory. Blood is sent in an EDTA tube and analyzed using the HPLC Bio-Rad Variant II (4). The assay has an imprecision (CV) of 1.22% at HbA1c level of 5.3%, a CV of 1.16% at HbA1c level of 9.8% and the total allowable error (TEa) is at 1.4% (4).

Additionally, in certain institutions, POC testing for HbA1c has been introduced offering rapid results and increased accessibility for patients (5). In Red Cross Children's Hospital, the standard of care for HbA1c measurement is the POC DCA Vantage Analyzer by Siemens (5). The DCA HbA1c test method has been evaluated by the NHLS, and is managed and supported by the NHLS, is NGSP certified and is traceable to IFCC reference materials and test methods. The mean total CVs for HbA1c were 2.6% (low control) and 3.2% (high control). The maximum between-run CV was 1.1%, and the maximum between-site CV was 0.8%. The DCA Vantage has an HbA1c range from 2.5% until 14%, thus, participants at Red Cross Children’s Hospital with an HbA1c result over 14, were tested by NHLS. However, those with lower results were only tested with the POC tool.

On June 22, 2024, the NHLS became the victim of a cyber-attack affecting the South African public health system and its delivery of patient care 6). The entire NHLS system became unavailable, with no access to documents, laboratory systems, or electronic sample testing (6). The attack placed patients’ safety and confidentiality at risk, and HCPs could not access historical or current results (6). As a mitigation plan, our team hired a private laboratory (AMPATH) to continue operations to ensure participants could test and receive their HbA1c results. As a result of this, the methods to assess HbA1c, especially at month 9 could differ among participants. There were 41 participants who had HbA1c results from both methods. There were 28 participants who only had results from the private laboratory. 146 participants only had results from NHLS. And 33 participants did not have any results from that visit. For that reason, a Bland-Altman analysis was conducted to compare both methods with the results from those participants who had results analysed by both methods (Figure S1). The analysis reported a mean bias, or average difference between the two methods, of 0.4. On average, NHLS reports values that are 0.4 units higher than AMPATH. However, this bias is not constant across the range of %HbA1c. At lower %HbA1c values (below 10), the bias tends to be negative, indicating that AMPATH reports higher values than NHLS. In contrast, at higher %HbA1c values, the bias becomes positive, with NHLS producing higher results. To account for this measurement heterogeneity, the laboratory source was included as a fixed effect in the primary modeling. This adjustment controls the systematic differences between methods and prevents laboratory-specific bias from confounding the primary outcomes.

**Figure S1. Agreement among laboratory methods for HbA1c conducted at NHLS and AMPATH**

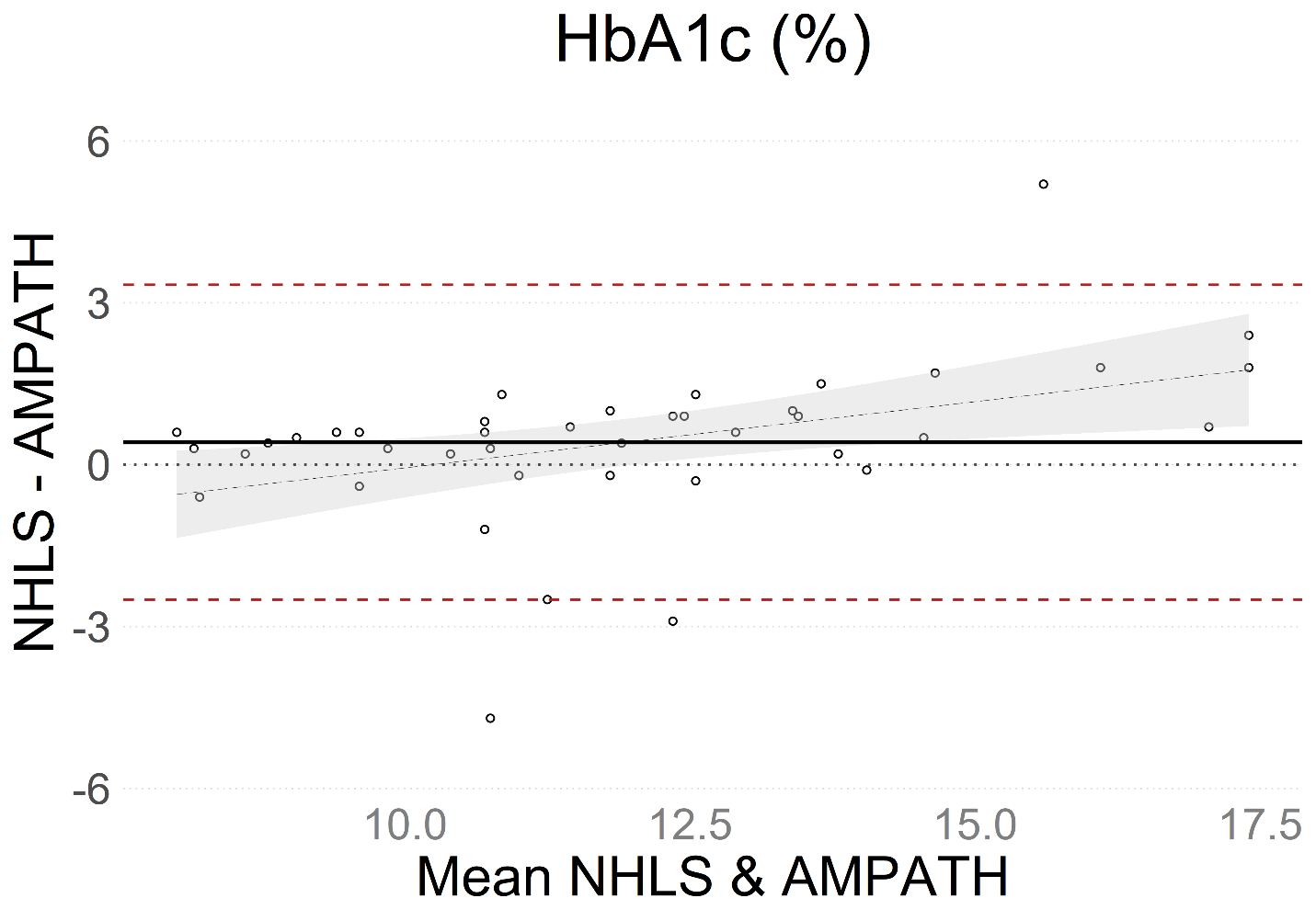

This Bland-Altman plot illustrates the agreement between the two laboratory measurements of HbA1c (%) at Visit 5. Analysis was restricted to participants with concurrent results available from both methods (n = 41). The y-axis represents the difference between methods (AMPATH minus NHLS), and the x-axis represents the mean of the two measurements. The solid horizontal line indicates the mean bias 0.4, representing the systematic difference between methods. The dashed horizontal lines represent the 95% limits of agreement.

**Figure S2. Trial profile for the ACCEDE trial in South Africa.**

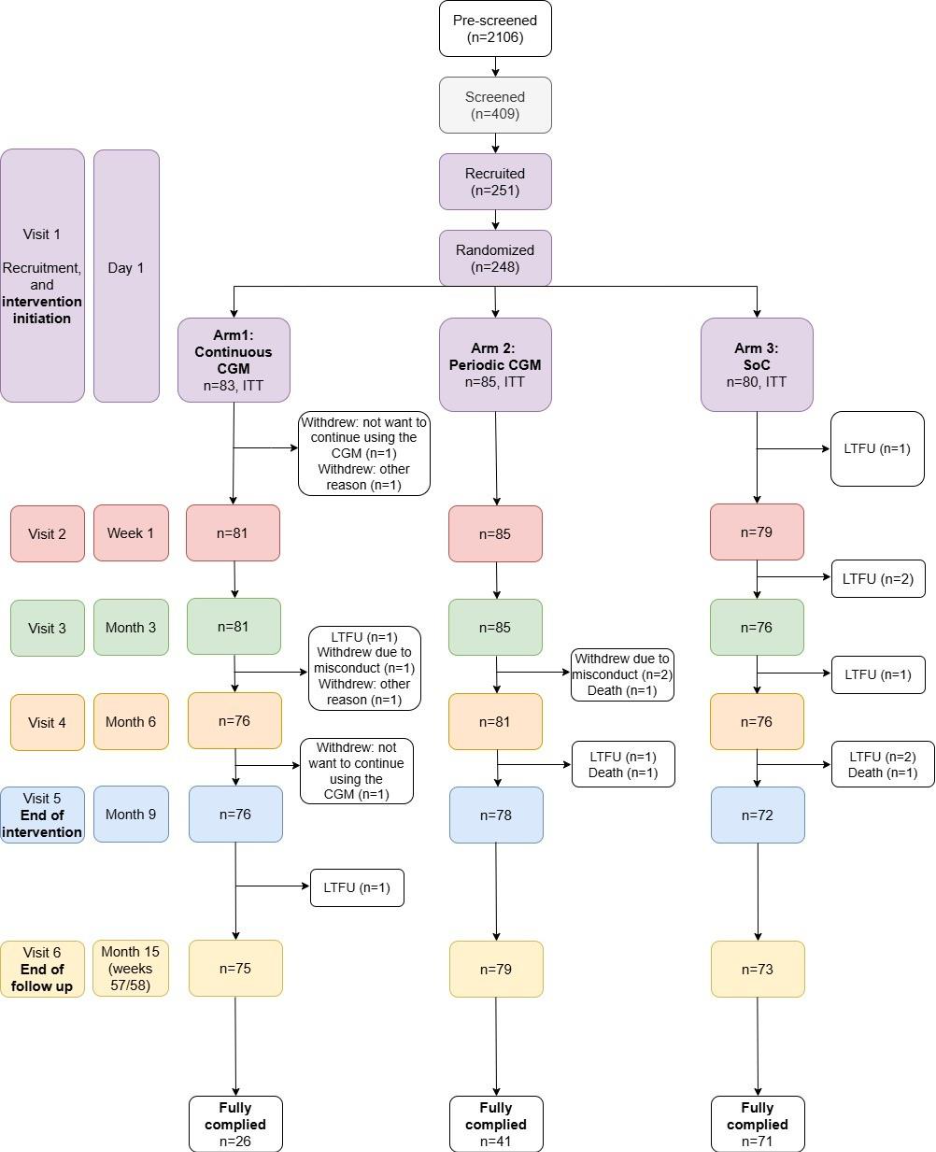

ITT: Intention to treat

**Table S1. Self-reported sociodemographic data of ITT participants in the ACCEDE trial, by arm**.

Data are presented as n (%) or median (IQR). Sample size (N) per variable may vary due to missing data; percentages are calculated based on non-missing values. Total missing cases (n) per arm are as follows: HbA1c (Arm1: 2; Arm 2: 1; Arm 3: 2); Blood glucose checks/day (Arm 1: 2); Hypoglycemic episodes/week (Arm 1: 5; Arm 2: 2; Arm 3: 6); and DKA history (Arm 1: 3; Arm 2: 4).

|  | **ARM 1**  **N = 83** | **ARM 2**  **N = 85** | **ARM 3**  **N = 80** |
| --- | --- | --- | --- |
| **Gender: Women/Girls** | 51 (61.4%) | 55 (64.7%) | 44 (55.0%) |
| **Age (years)** | 15.8 (12.6, 27.0) | 16.1 (12.8, 25.9) | 18.0 (13.7, 26.0) |
| **Age group** | | | |
| **Paediatric (4 to under 10 years old)** | 8 (9.6%) | 11 (12.9%) | 5 (6.3%) |
| **Adolescent (10 to under 20 years old)** | 43 (51.8%) | 40 (47.1%) | 41 (51.3%) |
| **Adult (20 years old and above)** | 32 (38.6%) | 34 (40.0%) | 34 (42.5%) |
| **Highest level of education completed** | | | |
| **Primary** | 24 (28.9%) | 23 (27.1%) | 18 (22.5%) |
| **Secondary** | 24 (28.9%) | 28 (32.9%) | 31 (38.8%) |
| **Tertiary** | 10 (12.0%) | 9 (10.6%) | 8 (10.0%) |
| **None** | 25 (30.1%) | 25 (29.4%) | 23 (28.8%) |
| **Employment status** | | | |
| **Employed full time** | 10 (12.0%) | 9 (10.6%) | 14 (17.5%) |
| **Employed part time** | 5 (6.0%) | 3 (3.5%) | 2 (2.5%) |
| **Other: self-employed, student, homemaker, retired or other** | 4 (4.8%) | 7 (8.2%) | 10 (12.5%) |
| **None** | 20 (24.1%) | 19 (22.4%) | 16 (20.0%) |
| **Not applicable (for children/adolescents)** | 44 (53.0%) | 47 (55.3%) | 38 (47.5%) |
| **History of comorbidities** | | | |
| **None** | 55 (67.9%) | 50 (58.8%) | 52 (65.8%) |
| **Hypertension** | 16 (19.8%) | 17 (20.0%) | 11 (13.9%) |
| **Dyslipidaemia** | 13 (16.0%) | 18 (21.2%) | 15 (19.0%) |
| **Thyroid disorders** | 8 (9.9%) | 4 (4.7%) | 3 (3.8%) |
| **Coeliac disease** | 0 (0.0%) | 1 (1.2%) | 1 (1.3%) |
| **HIV** | 1 (1.2%) | 1 (1.2%) | 1 (1.3%) |
| **Other** | 10 (12.3%) | 12 (14.1%) | 12 (15.2%) |
| **Missing** | 2 (2.4%) | 0 (0.0%) | 1 (1.3%) |
| **Previous HbA1c (%) (past 3 months)** | 11.7 (11.0, 13.2) | 11.8 (10.9, 12.6) | 11.8 (10.9, 12.8) |
| **Years living with T1D** | 7.0 (4.0, 13.0) | 7.0 (4.0, 13.0) | 10.0 (4.0, 14.5) |
| **Psychosocial factors of relevance** | | | |
| **None** | 60 (74.1%) | 68 (80.0%) | 53 (67.1%) |
| **Stress** | 8 (9.9%) | 2 (2.4%) | 13 (16.5%) |
| **Anxiety** | 6 (7.4%) | 3 (3.5%) | 7 (8.9%) |
| **Depression** | 10 (12.3%) | 5 (5.9%) | 8 (10.1%) |
| **Eating disorders** | 5 (6.2%) | 0 (0.0%) | 1 (1.3%) |
| **Economic instability** | 4 (4.9%) | 5 (5.9%) | 9 (11.4%) |
| **Don’t know/Missing** | 0 (0%) | 2 (2.4%) | 0 (0%) |
| **Average times checking blood glucose levels in a day (self-reported)** | | | |
| **0** | 0 (0.0%) | 1 (1.2%) | 5 (6.3%) |
| **1-3** | 47 (58.0%) | 42 (49.4%) | 47 (58.8%) |
| **4-6** | 32 (39.5%) | 37 (43.5%) | 27 (33.8%) |
| **More than 6** | 2 (2.5%) | 5 (5.9%) | 1 (1.3%) |
| **Number of hypoglycemic episodes per week** | | | |
| **0** | 21 (26.9%) | 8 (9.6%) | 16 (21.6%) |
| **1-2** | 22 (28.2%) | 38 (45.8%) | 30 (40.5%) |
| **More than 2** | 35 (44.9%) | 37 (44.6%) | 28 (37.8%) |
| **Number of DKA within the last 12 months** | | | |
| **0** | 46 (57.5%) | 44 (54.3%) | 53 (66.3%) |
| **1** | 25 (31.3%) | 19 (23.5%) | 20 (25.0%) |
| **More than 1** | 9 (11.3%) | 18 (22.2%) | 7 (8.8%) |
| **Combinations of types of insulin currently used** | | | |
| **Pre-mixed** | 6 (7.2%) | 10 (11.8%) | 2 (2.5%) |
| **Basal-Bolus** | 66 (79.5%) | 69 (81.2%) | 71 (88.8%) |
| **Other** | 10 (12.0%) | 6 (7.1%) | 7 (8.8%) |
| **Do not know** | 1 (1.2%) | 0 (0.0%) | 0 (0.0%) |
| **History using CGM device** | 7 (8.4%) | 9 (10.6%) | 4 (5.0%) |
| **Freestyle Libre** | 6 (7.2%) | 7 (8.2%) | 3 (3.8%) |
| **Dexcom** | 0 (0.0%) | 1 (1.2%) | 0 (0.0%) |
| **Medtronic** | 1 (1.2%) | 0 (0.0%) | 0 (0.0%) |
| **Other** | 0 (0.0%) | 1 (1.2%) | 1 (1.3%) |
| **History of diagnosis of other medical conditions** | 22 (26.5%) | 28 (32.9%) | 29 (36.3%) |
| **Caregiver's characteristics** | | | |
| **Caregiver relationship** | | | |
| **Biological Father/Mother** | 37 (80.4%) | 40 (83.3%) | 34 (85.0%) |
| **Grandfather/Grandmother** | 5 (10.9%) | 4 (8.3%) | 5 (12.5%) |
| **Legal guardian/other family member** | 4 (8.7%) | 4 (8.3%) | 1 (2.5%) |
| **Caregiver's age** | 41.0 (35.0, 49.0) | 39.0 (34.0, 45.0) | 41.0 (35.5, 49.0) |
| **Gender: Women** | 37 (80.4%) | 43 (89.6%) | 34 (85.0%) |
| **Caregiver's education** | | | |
| **Primary** | 9 (19.6%) | 7 (14.6%) | 5 (12.5%) |
| **Secondary** | 27 (58.7%) | 30 (62.5%) | 26 (65.0%) |
| **Tertiary** | 10 (21.7%) | 11 (22.9%) | 8 (20.0%) |
| **None** | 0 (0.0%) | 0 (0.0%) | 1 (2.5%) |
| **Caregiver's employment status** | | | |
| **Employed full time** | 17 (37.0%) | 15 (31.3%) | 12 (30.0%) |
| **Employed part time** | 4 (8.7%) | 6 (12.5%) | 4 (10.0%) |
| **Self-employed, student, homemaker, retired or other** | 10 (21.7%) | 8 (16.7%) | 12 (30.0%) |
| **None** | 15 (32.6%) | 19 (39.6%) | 12 (30.0%) |

**Table S2. Sociodemographic data of FC participants in the ACCEDE trial, by arm**

Data are presented as n (%) or median (IQR). Sample size (N) per variable may vary due to missing data; percentages are calculated based on non-missing values. Total missing cases (n) per arm are as follows: HbA1c (Arm 2: 1; Arm 3: 2); Blood glucose checks/day (Arm 1: 1); Hypoglycemic episodes/week (Arm 1: 3; Arm 2: 2; Arm 3: 6); and DKA history (Arm 1: 3; Arm 2: 1).

|  | ARM 1  N = 26 | ARM 2  N = 41 | ARM 3  N = 71 |
| --- | --- | --- | --- |
| Gender: Women/Girls | 14 (53.8%) | 27 (65.9%) | 40 (56.3%) |
| Age (years) | 17.1 (12.0, 30.9) | 15.7 (12.4, 21.7) | 15.9 (13.4, 26.1) |
| Age group | | | |
| Paediatric (4 to under 10 years old) | 4 (15.4%) | 5 (12.2%) | 5 (7.0%) |
| Adolescent (10 to under 20 years old) | 10 (38.5%) | 23 (56.1%) | 36 (50.7%) |
| Adult (20 years old and above) | 12 (46.2%) | 13 (31.7%) | 30 (42.3%) |
| Highest level of education completed | | | |
| Primary | 7 (26.9%) | 13 (31.7%) | 17 (23.9%) |
| Secondary | 8 (30.8%) | 12 (29.3%) | 27 (38.0%) |
| Tertiary | 3 (11.5%) | 3 (7.3%) | 5 (7.0%) |
| None | 8 (30.8%) | 13 (31.7%) | 22 (31.0%) |
| Employment status | | | |
| Employed full time | 3 (11.5%) | 4 (9.8%) | 10 (14.1%) |
| Employed part time | 1 (3.8%) | 1 (2.4%) | 2 (2.8%) |
| Other: self-employed, student, homemaker, retired or other | 2 (7.7%) | 4 (9.8%) | 8 (11.3%) |
| None | 8 (30.8%) | 6 (14.6%) | 15 (21.1%) |
| Not applicable (for children/adolescents) | 12 (46.2%) | 26 (63.4%) | 36 (50.7%) |
| History of comorbidities | | | |
| None | 16 (61.5%) | 26 (63.4%) | 47 (66.2%) |
| Hypertension | 4 (15.4%) | 8 (19.5%) | 10 (14.1%) |
| Dyslipidemia | 6 (23.1%) | 9 (22.0%) | 12 (16.9%) |
| Thyroid disorders | 5 (19.2%) | 1 (2.4%) | 3 (4.2%) |
| Celiac disease | 0 (0.0%) | 1 (2.4%) | 1 (1.4%) |
| HIV | 1 (3.8%) | 0 (0.0%) | 1 (1.4%) |
| Other | 3 (11.5%) | 4 (9.8%) | 12 (16.9%) |
| Missing | 0 (0.0%) | 0 (0.0%) | 0 (0.0%) |
| Previous HbA1c (%) (past 3 months) | 11.4 (10.9, 12.7) | 11.9 (10.5, 13.0) | 11.7 (10.9, 12.8) |
| Years living with T1D | 6.5 (3.0, 13.0) | 6.0 (4.0, 11.0) | 10.0 (4.0, 15.0) |
| Psychosocial factors of relevance | | | |
| None | 19 (73.1%) | 36 (87.8%) | 48 (67.6%) |
| Stress | 3 (11.5%) | 1 (2.4%) | 12 (16.9%) |
| Anxiety | 3 (11.5%) | 1 (2.4%) | 6 (8.5%) |
| Depression | 5 (19.2%) | 1 (2.4%) | 7 (9.9%) |
| Eating disorders | 2 (7.7%) | 0 (0.0%) | 1 (1.4%) |
| Economic instability | 1 (3.8%) | 2 (4.9%) | 8 (11.3%) |
| Don’t know/Missing | 0 (0.0%) | 0 (0.0%) | 0 (0.0%) |
| Average times checking blood glucose levels in a day (self-reported) | | | |
| 0 | 0 (0.0%) | 1 (2.4%) | 4 (5.6%) |
| 1-3 | 13 (52.0%) | 13 (31.7%) | 42 (59.2%) |
| 4-6 | 11 (44.0%) | 23 (56.1%) | 24 (33.8%) |
| More than 6 | 1 (4.0%) | 4 (9.8%) | 1 (1.4%) |
| Number of hypoglycemic episodes per week | | | |
| 0 | 8 (34.8%) | 6 (15.4%) | 14 (21.5%) |
| 1-2 | 4 (17.4%) | 18 (46.2%) | 27 (41.5%) |
| More than 2 | 11 (47.8%) | 15 (38.5%) | 24 (36.9%) |
| Number of DKA within the last 12 months | | | |
| 0 | 13 (56.5%) | 19 (47.5%) | 47 (66.2%) |
| 1 | 10 (43.5%) | 12 (30.0%) | 17 (23.9%) |
| More than 1 | 0 (0.0%) | 9 (22.5%) | 7 (9.9%) |
| Combinations of types of insulin currently used | | | |
| Pre-mixed | 1 (3.8%) | 3 (7.3%) | 1 (1.4%) |
| Basal-Bolus | 22 (84.6%) | 36 (87.8%) | 65 (91.5%) |
| Other | 2 (7.7%) | 2 (4.9%) | 5 (7.0%) |
| Do not know | 1 (3.8%) | 0 (0.0%) | 0 (0.0%) |
| History using CGM device | 3 (11.5%) | 5 (12.2%) | 3 (4.2%) |
| Freestyle Libre | 2 (7.7%) | 5 (12.2%) | 2 (2.8%) |
| Medtronic | 1 (3.8%) | 0 (0.0%) | 0 (0.0%) |
| Other | 0 (0.0%) | 0 (0.0%) | 1 (1.4%) |
| (No) | 23 (88.5%) | 36 (87.8%) | 68 (95.8%) |
| History of diagnosis of other medical conditions | 8 (30.8%) | 11 (26.8%) | 25 (35.2%) |
| Caregiver's characteristics | | | |
| Caregiver relationship | | | |
| Biological Father/Mother | 12 (92.3%) | 22 (84.6%) | 32 (84.2%) |
| Grandfather/Grandmother | 0 (0.0%) | 2 (7.7%) | 5 (13.2%) |
| Legal guardian/Other family member | 1 (7.7%) | 2 (7.7%) | 1 (2.6%) |
| Caregiver's age | 41.0 (37.0, 43.0) | 40.0 (34.0, 47.0) | 42.0 (35.0, 49.0) |
| Gender: Women | 10 (76.9%) | 23 (88.5%) | 32 (84.2%) |
| Caregiver's education | | | |
| Primary | 2 (15.4%) | 2 (7.7%) | 5 (13.2%) |
| Secondary | 5 (38.5%) | 17 (65.4%) | 25 (65.8%) |
| Tertiary | 6 (46.2%) | 7 (26.9%) | 7 (18.4%) |
| None | 0 (0.0%) | 0 (0.0%) | 1 (2.6%) |
| Caregiver's employment status | | | |
| Employed full time | 6 (46.2%) | 6 (23.1%) | 12 (31.6%) |
| Employed part time | 2 (15.4%) | 4 (15.4%) | 3 (7.9%) |
| Self-employed, student, homemaker, retired or other | 3 (23.1%) | 7 (26.9%) | 12 (31.6%) |
| None | 2 (15.4%) | 9 (34.6%) | 11 (28.9%) |

**Table S3. HbA1c (%) levels, presented as Mean (SD), by visit and study arm, over the 9-month intervention period and subsequent 6-month follow-up among the ITT and FC populations with number of participants per visit.**

|  | ITT population | | | | | FC population | | | | |
| --- | --- | --- | --- | --- | --- | --- | --- | --- | --- | --- |
|  | **WK1** | **M3** | **M6** | **M9** | **M15** | **WK1** | **M3** | **M6** | **M9** | **M15** |
|  | (N=241; n=241) | (N=211; n=211) | (N=202; n=202) | (N=215; n=256) | (N=214; n=214) | (N=135; n=135) | (N=121; n=121) | (N=120; n=120) | (N=132; n=155) | (N=131; n=131) |
| ARM 1 | 12.31 (2.00) | 11.54 (2.01) | 11.51 (2.22) | 11.25 (1.69) | 11.76 (2.26) | 11.59 (1.95) | 10.67 (1.37) | 10.60 (1.61) | 10.48 (1.03) | 11.12 (1.42) |
| ARM 2 | 11.95 (1.59) | 11.21 (1.88) | 10.77 (1.84) | 11.07 (2.25) | 11.50 (2.39) | 11.96 (1.69) | 11.10 (1.81) | 10.52 (1.77) | 10.76 (2.26) | 11.43 (2.61) |
| ARM 3 | 12.30 (1.91) | 11.92 (1.90) | 11.84 (2.31) | 11.44 (2.22) | 11.81 (2.59) | 12.25 (1.95) | 11.94 (1.95) | 11.81 (2.34) | 11.44 (2.23) | 11.83 (2.62) |

*N = number of participants; n = number of HbA1c observations (N and n can differ for participants with repeated HbA1c measures). Arm 1: continuous CGM use for 9 months; Arm 2: periodic CGM use for 2-week periods every 3 months; and Arm 3: standard of care.

**Figure S3. Adjusted HbA1c levels and change from baseline over time by trial arm for the FC population**

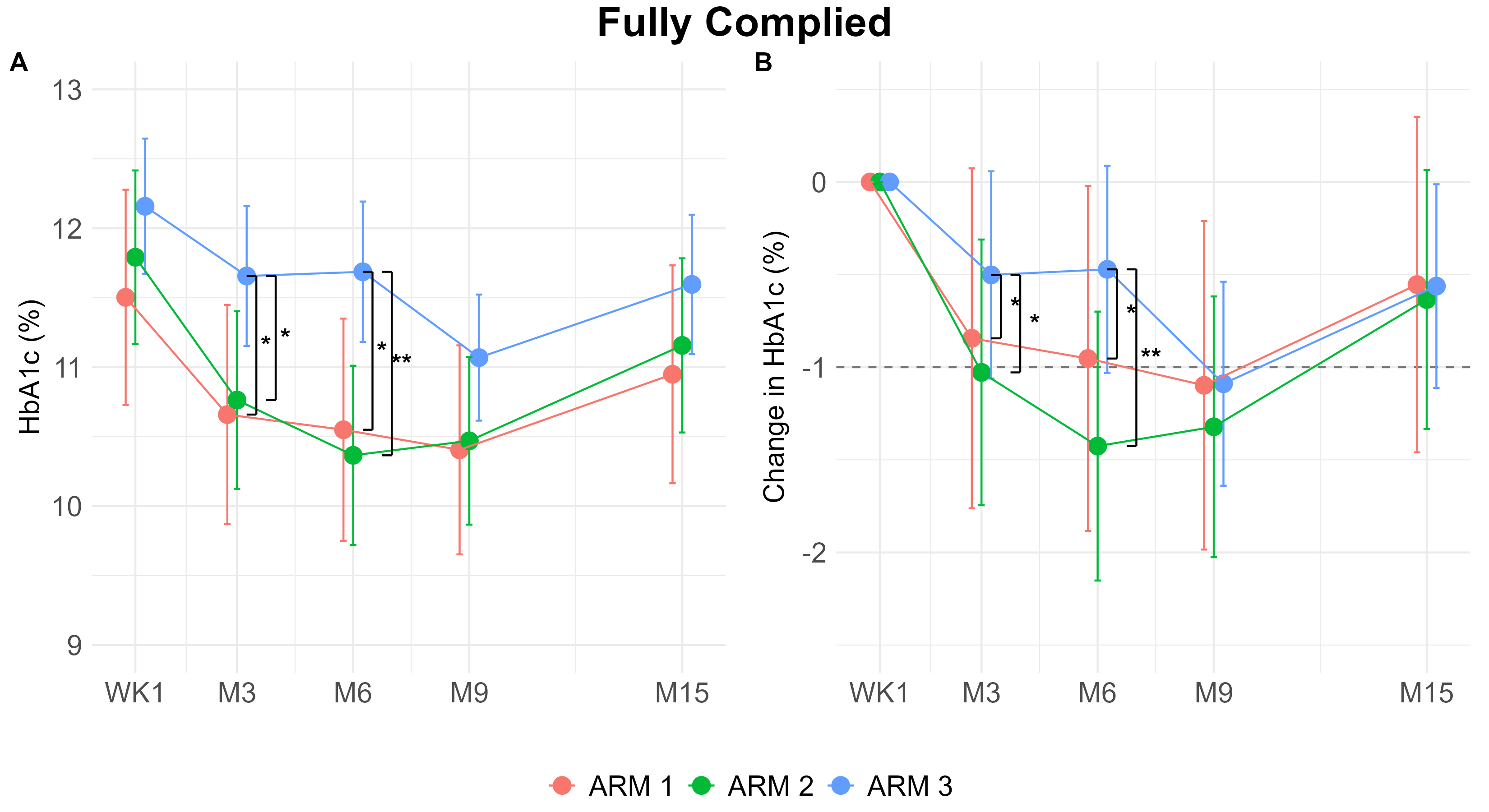

Arm 1: Continuous CGM use, Arm 2: Periodic CGM use, Arm 3: Standard of care, WK: week; M: month.

Panel A show the estimated marginal mean HbA1c levels (%) over time. Panel B represents the estimated mean change from baseline (Week 1) in HbA1c levels. All values are derived from a linear mixed-effects model. Solid points and connecting lines represent the estimated means, while vertical error bars denote the 95% confidence intervals. The vertical segments with corresponding asterisks indicate statistically significant differences between the compared trial arms at specific visits (*** p < 0.001, ** p < 0.01, * p < 0.05). P-values were calculated from pairwise contrasts of estimated marginal means and adjusted for multiple comparisons using the Benjamini-Hochberg's method. The dashed line in B marks clinical significance in change.

**Table S4. Linear mixed-effects model estimating HbA1c levels (%) by visit, arm, and adjusted by method, gender, and age at baseline with a random intercept for each participant for the ITT and FC population.**

|  | ITT population | | | FC population | | |
| --- | --- | --- | --- | --- | --- | --- |
|  | **Beta** | **95% CI** | **p-value** | **Beta** | **95% CI** | **p-value** |
| (Intercept) | 13 | 13, 14 |  | 13 | 12, 14 |  |
| Visit |  |  | <0.001 |  |  | 0.02 |
| WK1 | — | — |  | — | — |  |
| M3 | -0.79 | -1.2, -0.37 |  | -0.84 | -1.6, -0.13 |  |
| M6 | -0.89 | -1.3, -0.46 |  | -0.95 | -1.7, -0.22 |  |
| M9 | -1.1 | -1.6, -0.73 |  | -1.1 | -1.8, -0.40 |  |
| M15 | -0.61 | -1.0, -0.19 |  | -0.55 | -1.3, 0.15 |  |
| Arm |  |  | 0.26 |  |  | 0.3 |
| Arm 1 | — | — |  | — | — |  |
| Arm 2 | -0.33 | -0.92, 0.26 |  | 0.29 | -0.67, 1.3 |  |
| Arm 3 | 0.15 | -0.45, 0.75 |  | 0.66 | -0.22, 1.5 |  |
| Gender |  |  | 0.22 |  |  | 0.093 |
| Men/boys | — | — |  | — | — |  |
| Women/girls | 0.25 | -0.15, 0.66 |  | 0.47 | -0.07, 1.0 |  |
| Age, in years | -0.05 | -0.07, -0.03 | <0.001 | -0.05 | -0.07, -0.02 | <0.001 |
| Method |  |  | <0.001 |  |  | 0.002 |
| Public healthcare lab-based method (NHLS) | — | — |  | — | — |  |
| Private lab-based method: (Ampath) | -0.4 | -0.78, -0.02 |  | -0.18 | -0.67, 0.31 |  |
| Point-of-care method | -1.2 | -1.6, -0.75 |  | -0.86 | -1.4, -0.37 |  |
| Visit * Arm |  |  | 0.31 |  |  | 0.31 |
| M3 * ARM 2 | -0.04 | -0.62, 0.54 |  | -0.18 | -1.1, 0.73 |  |
| M6 * ARM 2 | -0.27 | -0.86, 0.33 |  | -0.47 | -1.4, 0.45 |  |
| M9 * ARM 2 | 0.19 | -0.37, 0.75 |  | -0.22 | -1.1, 0.65 |  |
| M15 * ARM 2 | 0.07 | -0.51, 0.65 |  | -0.08 | -0.97, 0.81 |  |
| M3 * ARM 3 | 0.28 | -0.32, 0.88 |  | 0.34 | -0.50, 1.2 |  |
| M6 * ARM 3 | 0.38 | -0.23, 0.99 |  | 0.48 | -0.37, 1.3 |  |
| M9 * ARM 3 | 0.06 | -0.51, 0.63 |  | 0.01 | -0.79, 0.81 |  |
| M15 * ARM 3 | -0.01 | -0.60, 0.59 |  | -0.01 | -0.84, 0.82 |  |

CI = Confidence Interval,  p-value obtained using Kenward-Roger’s method for denominator degrees-of-freedom and F-statistic. Significant values in bold.

**Table S5. Linear mixed-effects model fitted values by arm and change between arms for HbA1c levels (%) by visit for the FC population.**

|  | FC Population | | | | |
| --- | --- | --- | --- | --- | --- |
|  | **WK1** | **M3** | **M6** | **M9** | **M15** |
| Adjusted Mean (SE) [95% CI] | | | | | |
| ARM 1 | 11.50 (0.39)  [10.73, 12.28] | 10.66 (0.40)  [9.87, 11.45] | 10.55 (0.41)  [9.75, 11.35] | 10.41 (0.38)  [9.65, 11.16] | 10.95 (0.40)  [10.16, 11.73] |
| ARM 2 | 11.79 (0.32) [11.17, 12.42] | 10.76 (0.32) [10.12, 11.40] | 10.37 (0.33) [9.72, 11.01] | 10.47 (0.31) [9.87, 11.07] | 11.16 (0.32) [10.53, 11.78] |
| ARM 3 | 12.16 (0.25) [11.67, 12.65] | 11.66 (0.26) [11.15, 12.16] | 11.69 (0.26) [11.18, 12.19] | 11.07 (0.23) [10.62, 11.52] | 11.60 (0.25) [11.09, 12.10] |
| Change from Baseline (SE) [95% CI] | | | | | |
| ARM 1 | — | -0.84 (0.37)  [-1.76, 0.07] | -0.95 (0.37)  [-1.88, -0.02] | -1.10 (0.35) [-1.98, -0.21] | -0.55 (0.36) [-1.46, 0.35] |
| ARM 2 | — | -1.03 (0.29)  [-1.75, -0.31] | -1.43 (0.29)  [-2.15, -0.70] | -1.32 (0.28) [-2.03, -0.62] | -0.63 (0.28) [-1.33, 0.06] |
| ARM 3 | — | -0.50 (0.22)  [-1.06, 0.06] | -0.47 (0.22)  [-1.03, 0.09] | -1.09 (0.22) [-1.64, -0.54] | -0.56 (0.22) [-1.11, -0.01] |
| Between-Arm Comparisons | | | | | |
| ARM 1 - ARM 2 (Diff [95% CI]) | -0.29  [-1.47, 0.89] | -0.10  [-1.31, 1.11] | 0.18  [-1.04, 1.41] | -0.06  [-1.23, 1.11] | -0.21  [-1.40, 0.98] |
| ARM 1 - ARM 3 (Diff [95% CI]) | -0.66  [-1.74, 0.43] | -1.00  [-2.11, 0.11] | **-1.14**  **[-2.26, -0.02]** | -0.66  [-1.73, 0.40] | -0.65  [-1.74, 0.45] |
| ARM 2 - ARM 3 (Diff [95% CI]) | -0.37  [-1.29, 0.56] | -0.89  [-1.84, 0.06] | **-1.32**  **[-2.27, -0.37]** | -0.60  [-1.51, 0.31] | -0.44  [-1.37, 0.49] |

FC, Fully complied; SE, Standard Error; CI, Confidence Interval. Significant values in bold.

**Table S6.** Estimates of coefficient of variation (CV) for glucose concentrations, reported as mean (95% CI).

|  | ITT population | | | FC population | | |
| --- | --- | --- | --- | --- | --- | --- |
|  | **M3** | **M6** | **M9** | **M3** | **M6** | **M9** |
| ARM 1, Mean % CV (95% CI) | 46.3  (44.3, 48.3) | 44.4  (41.7, 47.1) | 46.0  (43.6, 48.4) | 45.0  (41.9, 48.0) | 45.0  (42.5, 47.5) | 45.0  (42.2, 47.8) |
| ARM 2, Mean % CV (95% CI) | 48.8  (46.7, 50.9) | 47.0  (44.5, 49.5) | 47.6  (45.0, 50.1) | 49.4  (46.2, 52.6) | 47.0  (43.7, 50.4) | 48.6  (45.8, 51.4) |
| Difference (Arm 2 - Arm 1) [95% CI] | -2.5  (-5.4, 0.4) | -2.6  (-6.2, 1.1) | -1.5  (-5.0, 1.9) | **-4.5**  **(-8.8, -0.1)** | -2.0  (-6.1, 2.1) | -3.6  (-7.5, 0.3) |

**Figure S4. Time in range for the continuous CGM arm (Arm 1) in the FC population.**

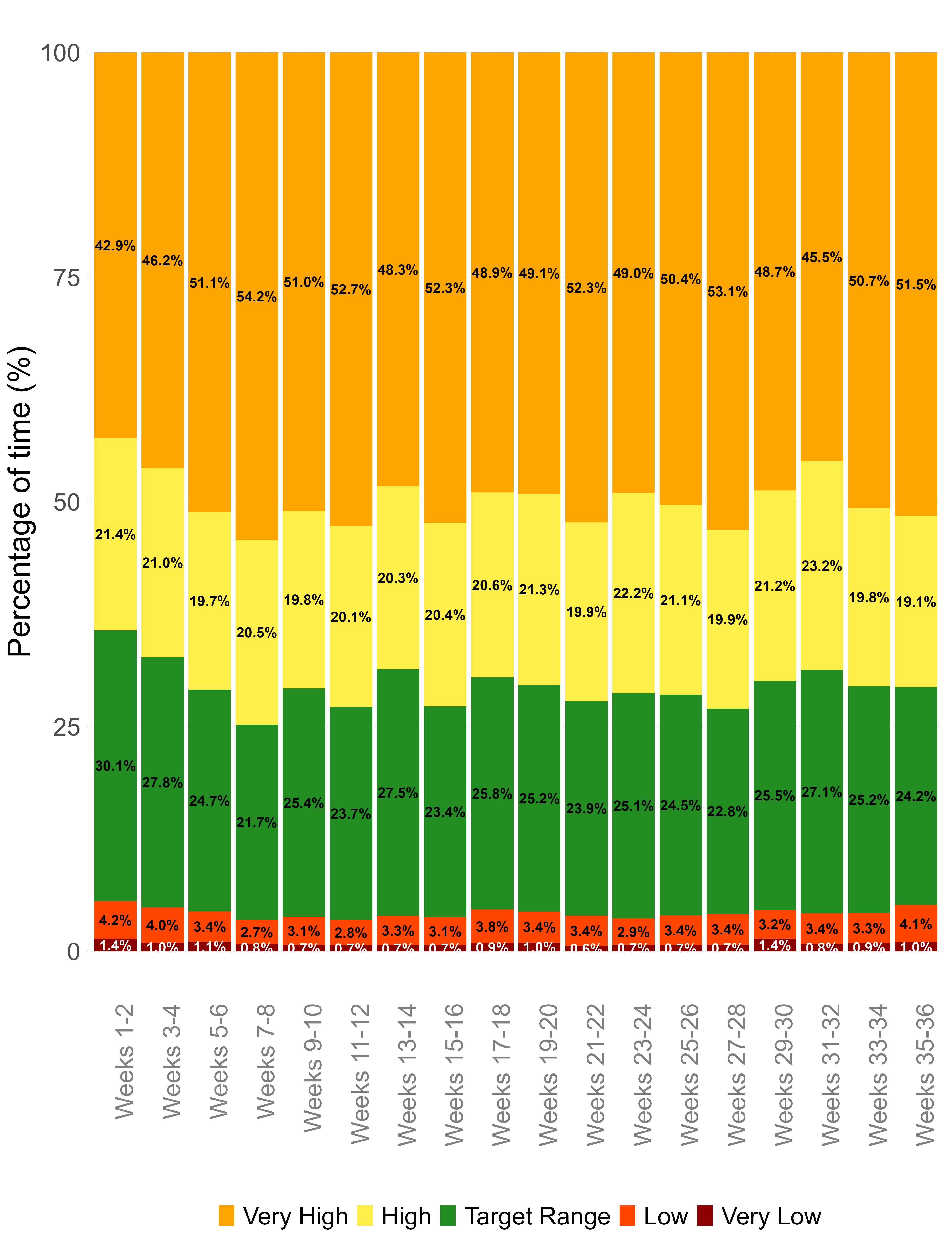

**Figure S5. Time in range for the continuous CGM arm (Arm 1) and the periodic CGM arm (Arm 2), by exposure to study visit, in the FC population.**

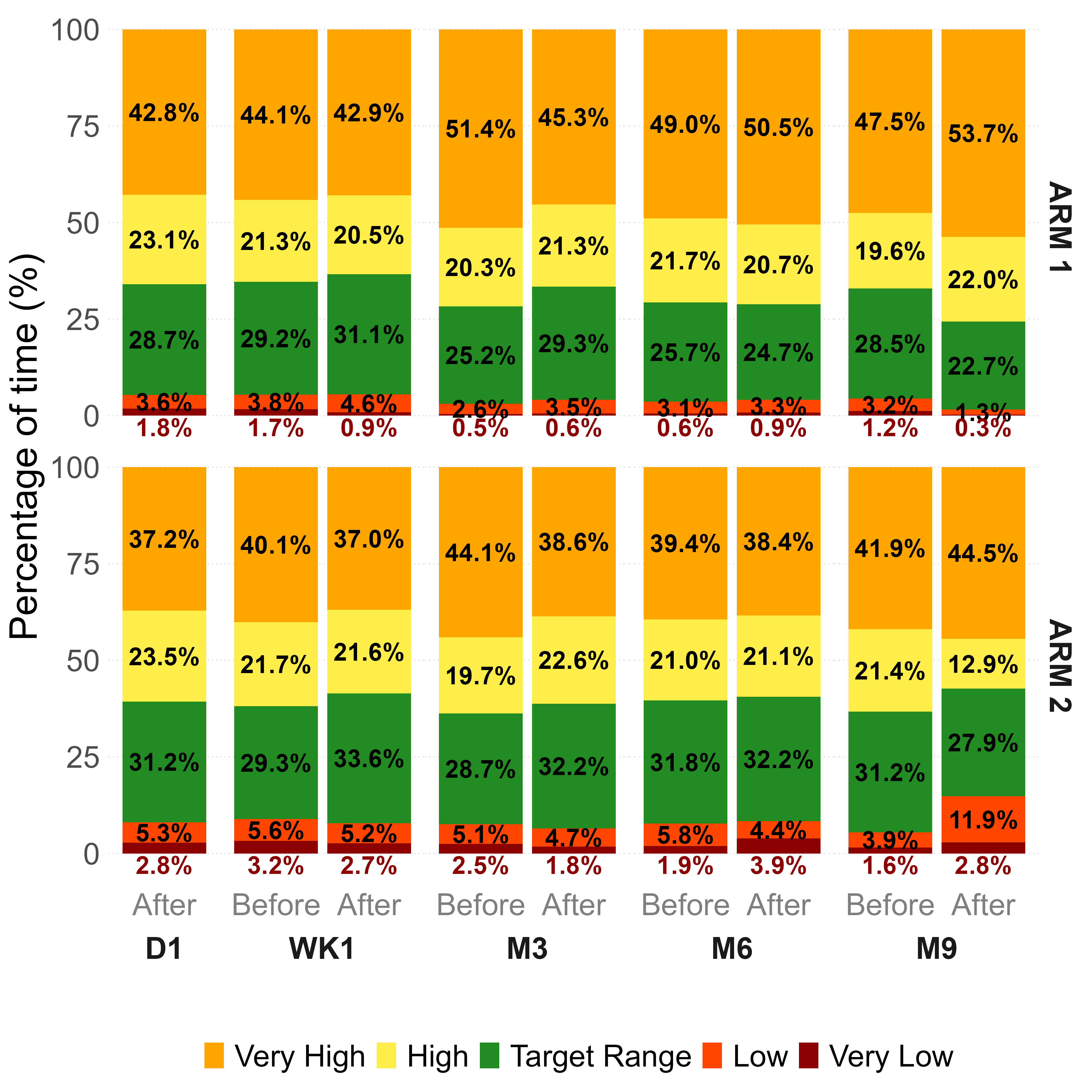

**Table S7. Hospitalizations per arm for the FC population**

|  | **ARM 1**  N = 26 | **ARM 2**  N = 41 | **ARM 3**  N = 71 |
| --- | --- | --- | --- |
| **Participants with ≥1 hospitalisation** | 5 (19.2%), | 11 (26.8%) | 16 (22.5%) |
| Mean number of hospitalizations per participant (SD) | 0.31 (0.74) | 0.37 (0.70) | 0.44 (1.02) |
| Total number of hospitalisations | 8 | 15 | 31 |
| **Participants with ≥1 diabetes-related hospitalization** | 5 (19.2%) | 10 (24.4%) | 15 (21.1%) |
| Mean number of diabetes-related hospitalizations per participant (SD) | 0.27 (0.60) | 0.34 (0.69) | 0.42 (1.02) |
| Total number of diabetes-related hospitalisations | 7 | 14 | 30 |
| **Participants with ≥1 DKA hospitalization** | 4 (15.4%) | 6 (14.6%) | 14 (19.7%) |
| Total number of DKA hospitalisation events | 6 | 9 | 21 |
| **Participants with ≥1 hypoglycaemic hospitalisation** | 0 (0.0%) | 4 (9.8%) | 3 (4.2%) |
| Total number of hypoglycaemic hospitalisation events | 0 | 4 | 5 |
| **Participants with ≥1 hyperglycaemic hospitalization** | 1 (3.8%) | 1 (2.4%) | 3 (4.2%) |
| Total number of hyperglycaemic hospitalisation events | 1 | 1 | 4 |

**Table S8. CGM scanning engagement by Arm 1 and 2 participants**

| Median (Q1, Q3) | **WK1** | | **M3** | | **M6** | | **M9** | |
| --- | --- | --- | --- | --- | --- | --- | --- | --- |
|  | **ARM 1** | **ARM 2** | **ARM 1** | **ARM 2** | **ARM 1** | **ARM 2** | **ARM 1** | **ARM 2** |
| **Self-reported scans per day** | 4.0 (2.0, 5.5) | 4.0 (2.0, 7.0) | 4.00 (3.00, 6.00) | 3.00 (2.00, 4.00) | 4.00 (3.00, 6.00) | 4.00 (2.00, 5.00) | 4.00 (2.00, 6.00) | 4.00 (2.00, 6.00) |
| **Estimated scans per day** (prior week) | 4.0 (3.0, 7.0) | 5.0 (3.0, 9.0) | 3.0 (0.0, 5.0) | 3.0 (0.0, 60.0) | 3.0 (0.0, 5.0) | 4.0 (1.0, 7.0) | 2.0 (0.0, 5.0) | 4.0 (0.5, 6.5) |
| **Scans per active day*** | 5.8 (3.0, 8.0) | 6.0 (4.0, 9.0) | 4.0 (3.0, 5.3) | 5.0 (3.0, 7.0) | 4.0 (3.0, 7.0) | 5.0 (3.0, 7.0) | 4.0 (3.0, 6.0) | 4.5 (3.0, 7.0) |

*Active days: days where participant scanned the CGM at least once
